# Personalized rTMS targeting of the DLPFC using ultra-low-field MRI

**DOI:** 10.64898/2026.12.23.26371377

**Authors:** Yishai Valter, Niranjan Khadka, Marom Bikson, Abhishek Datta

## Abstract

**Background:** MRI-guided targeting improves the accuracy of repetitive transcranial magnetic stimulation (rTMS) of the dorsolateral prefrontal cortex (DLPFC), but many patients cannot easily obtain an MRI scan. This barrier is greatest for rural patients and for emerging mobile, van-based TMS clinics. Portable ultra-low-field MRI could provide the planning scan at the point of care.

**Objective:** To determine whether 64 mT MRI, enhanced with deep-learning super-resolution, can replace 3T MRI for two forms of personalized DLPFC targeting: MNI-coordinate targets, and a parcel-guided target defined on each participant’s cortical surface.

**Methods:** We analyzed 23 healthy adults scanned at 3T and on a portable 64 mT scanner (Hyperfine Swoop; OpenNeuro ds006557). Low-field T1-weighted scans were converted to 1-mm images with SynthSR. Fifteen published left-DLPFC MNI coordinates were mapped into each participant with SynthMorph registration, once from the 3T scan and once from the low-field scan. A parcel-guided target, the junction of HCP-MMP1.0 areas 46, 9-46d and a9-46v, was located from each scan on FreeSurfer cortical surfaces registered to the atlas with MSMSulc. Targeting error was the Euclidean distance between low-field and 3T targets. We then simulated rTMS with SimNIBS on each participant’s 3T head model and compared the mean electric field in a 5-mm gray-matter sphere around the 3T target.

**Results:** Low-field MNI-coordinate targets lay 2.14 ± 0.95 mm from 3T targets (maximum 5.75 mm; 345 pairs), and the field at the true target changed by 0.52 ± 0.66%. Low-field parcel-guided targets lay 6.05 ± 3.54 mm from 3T targets (median 5.13 mm, range 0.86–14.46 mm). The cortical surfaces from the two scans agreed within about 1 mm, but the atlas parcels mapped onto them overlapped only partly (mean Dice 0.66–0.75). For the parcel-guided target the median field change was 0.7%, but three participants lost 6–9% of the field.

**Conclusions:** Super-resolved 64 mT MRI located MNI-based DLPFC targets within about 2 mm of 3T targets, with negligible change in delivered field. Parcel-guided targets were less reliable, because the surface-based atlas registration was sensitive to small differences in reconstructed folding. Portable MRI could support coordinate-based personalized rTMS in mobile clinics; parcel-guided targeting from low-field scans needs further development.

## 1. Introduction

Repetitive transcranial magnetic stimulation (rTMS) of the left dorsolateral prefrontal cortex (DLPFC) is an established treatment for various psychiatric and neurological disorders [1], but its effect depends on where in the DLPFC the coil is placed. The original targeting method known as the “5-cm rule” misses the DLPFC in more than one third of patients [2]. Other scalp-based targeting methods miss the intended target by about 5–7 mm on average [2,3]. Cap-based placement at the F3 position deviates from the intended site by about 10.7 mm on average, and in some individuals delivers less than half of the intended on-target electric field [4].

MRI-guided neuronavigation addresses these problems by locating the target on each patient’s own anatomy. In a randomized trial in treatment-resistant depression, neuronavigated targeting was associated with a better outcome at 4 weeks than the 5-cm method [5].

The main obstacle to personalized targeting is access to MRI, which adds cost and an extra appointment at a hospital or imaging center [4]. Universal MRI-based neuronavigation could place a prohibitive strain on MRI capacity and costs. These barriers fall hardest on rural patients, who may live hours from both a TMS clinic and an MRI scanner.

Mobile TMS clinics are emerging to increase accessibility to rTMS. Treatment devices mounted in vans can deliver TMS at satellite clinics in rural communities, and may later serve residential care facilities and remote hospitals [6, 7]. These units bring treatment to the patient, but they still depend on a conventional MRI elsewhere if targeting is to be personalized.

Portable ultra-low-field MRI could improve accessibility of personalized targeting. The Hyperfine Swoop operates at 64 mT with a permanent magnet. It needs no helium cooling or shielded room and plugs into a standard wall outlet [8]. A Swoop system has already been installed in a modified cargo van, with no significant differences in geometric distortion, signal-to-noise ratio or tissue segmentation compared with the same scanner in a laboratory [9]. A mobile clinic could therefore, in principle, carry both the scanner and the stimulator.

The obstacle is image quality. Ultra-low-field scans have low resolution and signal-to-noise ratio, which limits standard neuroimaging tools. Deep-learning super-resolution may address this: SynthSR converts scans of any contrast and resolution into 1-mm isotropic, MPRAGE-like T1-weighted images [10]. A version trained for 64 mT data produced brain volumes highly correlated with high-field MRI (r = 0.92 for the whole cerebrum) [11]. Ultra-low-field morphometry is also reliable across scanners and corresponds closely to 3T [12]. Preliminary work suggests that super-resolved low-field scans can support electric-field modeling for brain stimulation [13]. Whether they can locate personalized DLPFC targets accurately enough for rTMS has not been tested systematically.

Coordinate-based targets are not the only personalized approach. Parcel-guided rTMS aims at a cortical area defined by the Human Connectome Project multimodal parcellation (HCP-MMP1.0) [14], located on each patient’s own reconstructed cortical surface. In an open-label pilot study, all ten patients with treatment-resistant depression who had not responded to standard rTMS responded to rTMS targeted at DLPFC parcel 46 [15]. A virtual neuronavigation system now locates parcel 46 from a structural MRI and delivers the target through individualized 3D-printed headgear [16]. Because parcel-guided targeting needs only a structural scan, it is a natural candidate for portable MRI. It does, however, depend on cortical-surface reconstruction and surface-based atlas registration, which may be more sensitive to image quality than volumetric registration.

Here we test whether SynthSR-enhanced 64 mT MRI can replace 3T MRI for both forms of personalized DLPFC targeting. In 23 healthy adults scanned on both systems, we mapped 15 published DLPFC coordinates into each participant’s brain and located a parcel-guided target on each participant’s cortical surface, using each scan in turn. We then measured the distance between the low-field and 3T targets. Finally, we simulated rTMS with realistic head models to estimate how much the targeting error changes the electric field at the true target.

## 2. Methods

### 2.1 Participants and MRI data

We used a publicly available dataset (OpenNeuro ds006557, version 1.0.2) [12]. It contains 23 healthy adults aged 20–69 years, recruited across five age strata. Each participant was scanned at 3T (GE SIGNA Premier, 48-channel head coil) with 1-mm isotropic T1-weighted MPRAGE and T2-weighted sequences. In the same visit they were scanned on a 64 mT portable scanner (Hyperfine Swoop, hardware 1.7, software 8.6.0) [12]. From the 64 mT session we used the isotropic T1-weighted scan (about 2.3 mm isotropic; session “HFC” in the dataset). The processing pipeline is summarized in Figure 1 (target localization on each scan) and Figure 2 (comparison of the two scans).

**Figure 1.**
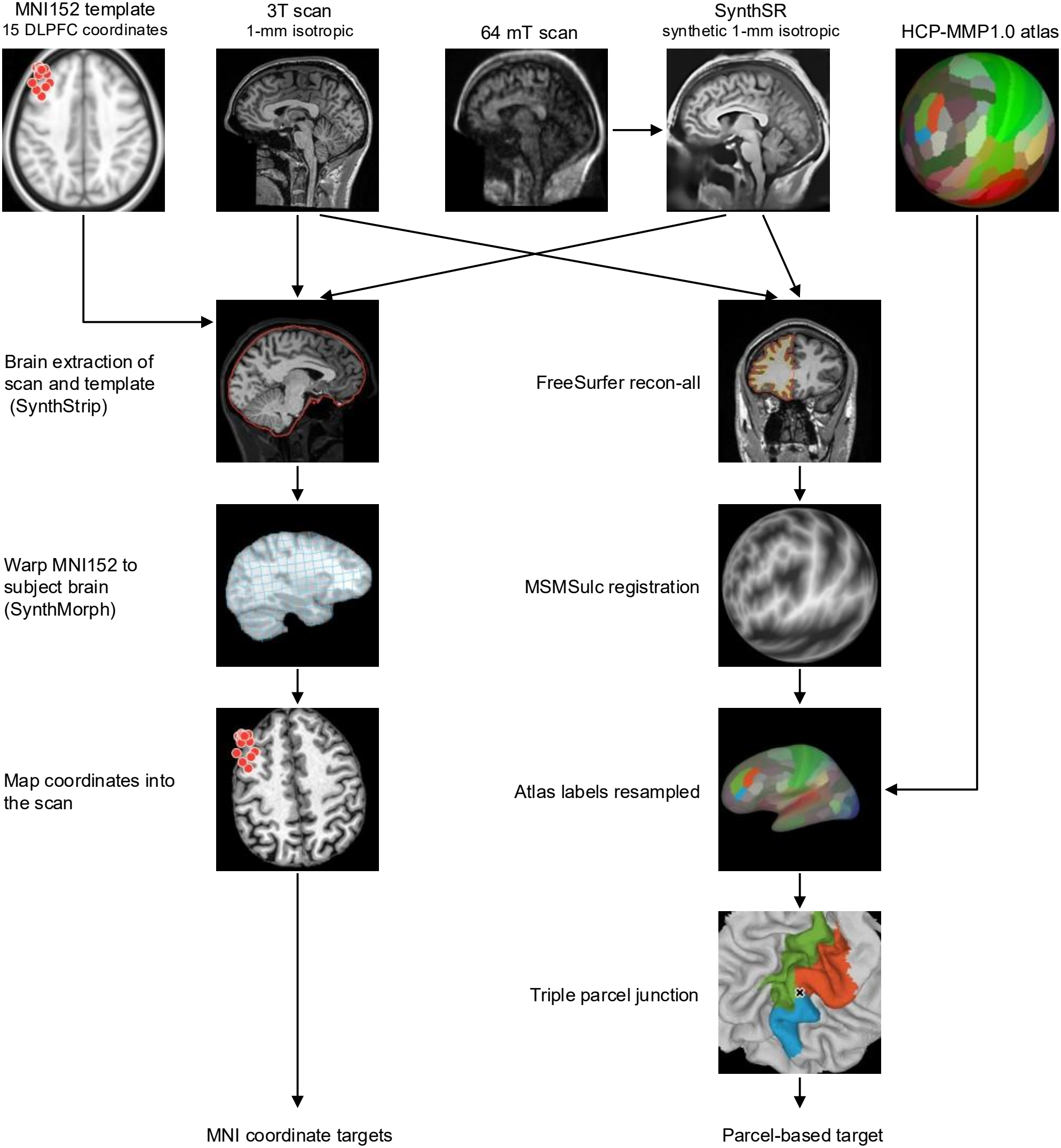
Target localization pipeline, applied separately to each participant’s 3T T1-weighted scan and to the SynthSR image derived from the 64 mT scan. Left branch: MNI-coordinate targets T1–T15 (Section 2.5). Right branch: parcel-guided target T16 (Section 2.6).

**Figure 2.**
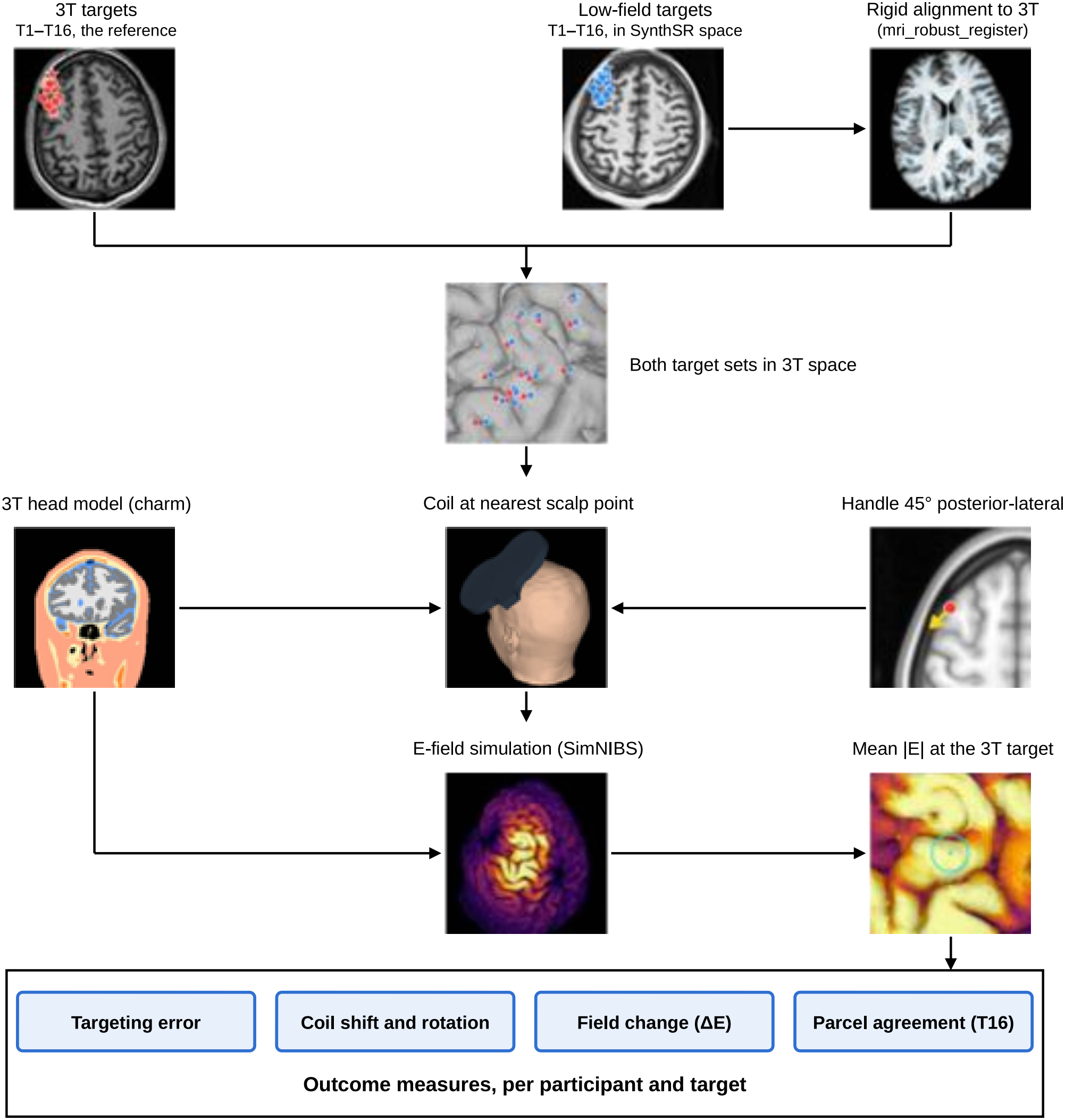
Comparison of low-field and 3T targets. Low-field targets were moved into 3T space with the rigid transform from Section 2.4. For each target, the coil was placed once from the 3T target and once from the low-field target, and both placements were simulated on the participant’s 3T head model (Sections 2.7–2.9). Parcel agreement was computed for T16 only (Section 2.6).

**Figure 3.**
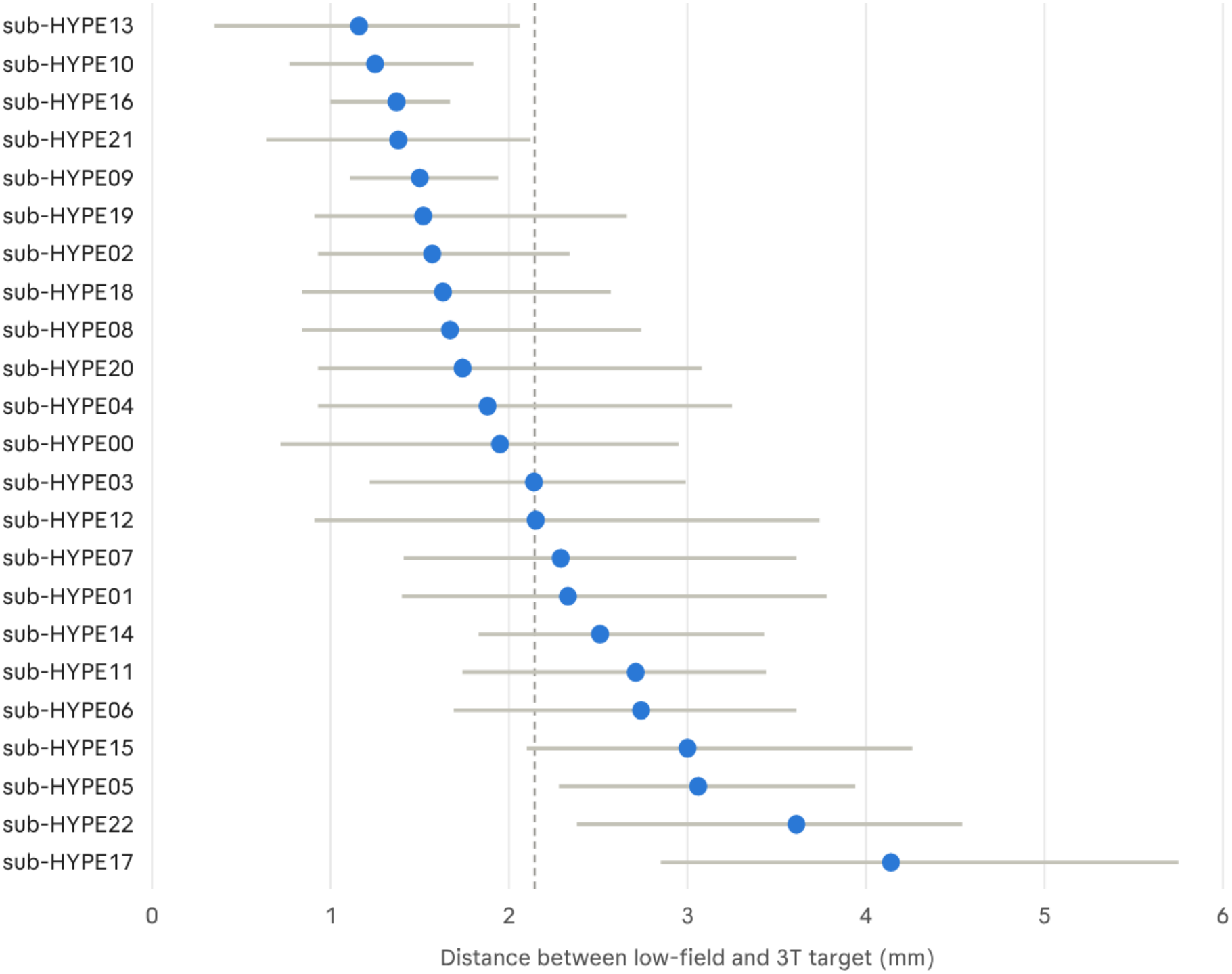
Distance between low-field and 3T DLPFC targets for each participant, sorted by mean. Dots show the mean over the 15 targets and lines show the range; the dashed line marks the mean across participants.

### 2.2 Low-field super-resolution

Each 64 mT T1-weighted scan was converted into a 1-mm isotropic, MPRAGE-like volume with SynthSR [10,11]. We used `mri_synthsr` with the low-field model (`--lowfield`, v2) from FreeSurfer 7.4.1 [17]. No other preprocessing was applied before SynthSR.

### 2.3 Brain extraction (MNI template and subjects)

The Brains were extracted from the MNI template (1-mm MNI152 T1), each 3T T1 image and each SynthSR image with SynthStrip [18]. For the 3T scans we used the T1 image produced by the SimNIBS head-modeling pipeline (Section 2.7). This places the 3T targets in the same coordinate system as the head mesh used for the electric-field simulations.

### 2.4 Rigid alignment of low-field to 3T

Each SynthSR brain was aligned to the respective participant’s 3T brain with a six-degree-of-freedom rigid registration (`mri_robust_register`, FreeSurfer 7.4.1, with automatic outlier saturation and global intensity scaling) [19], initialized in every participant with a rigid transform estimated by SynthMorph [20,21]. In a clinical workflow, no rigid alignment to 3T would be needed: the low-field scan would itself be the planning image. The rigid step here served only to compare the two scans in one space.

### 2.5 MNI-coordinate targets (T1–T15)

The MNI template brain was registered to each subject brain with SynthMorph [20,21]. This was done separately for the 3T brain and for the SynthSR brain in its native space. Each registration ran in two stages: an affine registration, then a deformable registration initialized with the affine result (default regularization; 192-voxel registration space).

SynthMorph returns a displacement field u defined on the fixed (subject) grid, which maps each subject location x to the template location x + u(x). To map an MNI coordinate p into subject space, we solved x + u(x) = p by fixed-point iteration with trilinear interpolation of u, followed by a damped update where needed.

The 15 left-DLPFC coordinates in Table 1, compiled from the literature by Cash et al. [22], were mapped this way into each participant’s 3T space (the reference, “ground-truth” targets) and into native SynthSR space (low-field targets). Low-field targets were then moved into 3T space with the rigid transform from Section 2.4.

**Table 1.** MNI152 coordinates of the 15 left-DLPFC rTMS targets, as compiled by Cash et al. [22]. Descriptions follow that source.

| Target | Description | x (mm) | y (mm) | z (mm) | Source |
|---|---|---|---|---|---|
| T1 | 5-cm rule, average site | −41 | 16 | 54 | Fox et al., 2012 [23] |
| T2 | 5.5-cm rule, average site | −33 | 30 | 50 | Weigand et al., 2018 [24] |
| T3 | Non-responders, average site | −41 | 17 | 55 | Herbsman et al., 2009 [25] |
| T4 | Responders, average site | −46 | 23 | 49 | Herbsman et al., 2009 [25] |
| T5 | Neuronavigated TMS target | −46 | 45 | 38 | Fitzgerald et al., 2009 [5] |
| T6 | Neuronavigated TMS target | −50 | 30 | 36 | Rusjan et al., 2010 [26] |
| T7 | BA9 definition | −36 | 39 | 43 | Rajkowska & Goldman-Rakic, 1995 [27] |
| T8 | BA46 definition | −44 | 40 | 29 | Rajkowska & Goldman-Rakic, 1995 [27] |
| T9 | EEG F3 site | −37 | 26 | 49 | Herwig et al., 2003 [28] |
| T10 | EEG F3 site | −43 | 58 | 40 | Okamoto et al., 2004 [29] |
| T11 | Beam F3 | −43 | 46 | 32 | Cash et al., 2019 [30] |
| T12 | Optimal FC group target #1 (N = 98) | −44 | 38 | 34 | Fox et al., 2012 [23] |
| T13 | Optimal FC group target #2 (N = 98) | −38 | 44 | 26 | Fox et al., 2012 [23] |
| T14 | Optimal FC group target (N = 1000) | −42 | 44 | 30 | Weigand et al., 2018 [24] |
| T15 | Optimal FC group target (N = 2000) | −41 | 43 | 27 | Cash et al., 2019 [31] |

Registration quality was checked with brain-mask overlap (Dice coefficient). We compared each subject’s brain mask with the template brain mask warped into subject space, and the rigidly aligned SynthSR brain mask with the 3T brain mask.

### 2.6 Parcel-guided target (T16)

Cortical surfaces: Each participant’s 3T T1-weighted scan and SynthSR image were reconstructed separately with FreeSurfer 7.4.1 recon-all at default settings [17], without manual editing. The 3T reconstruction used the T1-weighted scan only, so that both reconstructions had a single T1-weighted input. All 46 reconstructions completed without error.

Atlas registration: The left hemisphere of each reconstruction was registered to the HCP fs_LR template following the HCP PostFreeSurfer pipeline [32]. White and pial surfaces were converted to GIFTI format in scanner coordinates, and the midthickness surface was taken as their vertex-wise average. FreeSurfer’s spherical registration was first carried to fs_LR through the HCP fsaverage-to-fs_LR deformation, and the native sphere was rotated to match it. The sphere was then registered to the fs_LR reference with MSMSulc: MSM v3.0 [33,34] driven by sulcal depth, with the HCP configuration (MSMSulcStrainFinalconf). Surface operations used Connectome Workbench 1.3.2 [35]. The left-hemisphere HCP-MMP1.0 labels [14] on the 32k fs_LR mesh, as distributed with the hcp_utils Python package, were resampled onto each native mesh through the MSMSulc sphere (barycentric interpolation, largest-weight label).

Junction target: The target was the point where parcel 46 meets parcels 9-46d and a9-46v. Junction vertices were native-mesh vertices whose 1-ring neighborhood (the vertex and its edge neighbors) contained all three labels, and the target was the centroid of the junction vertices on the midthickness surface.

Low-field junction in 3T space: The low-field junction was moved into 3T space with the rigid transform from Section 2.4, as for T1–T15. In all further analyses the junction is treated as a sixteenth target (T16). Parcel and surface agreement: To locate the source of disagreement, the low-field midthickness surface was moved rigidly into 3T space and each 3T vertex was matched to its nearest low-field vertex. We computed the Dice overlap of parcels 46, a9-46v and 9-46d between the 3T labels and the matched low-field labels, and the median and 95th-percentile surface distance within 25 mm of the 3T junction.

### 2.7 Head models

Individual head models were built from the 3T T1- and T2-weighted scans with the SimNIBS 4.5 `charm` pipeline at default settings [36,37]. `charm` segments the head into tissue classes and generates a tetrahedral volume mesh. All simulations, for both 3T and low-field targets, used the 3T head model, which represents each participant’s true anatomy.

### 2.8 Coil placement and electric-field simulations

For each target, the coil center was placed on the scalp node nearest the target, at the SimNIBS default coil-scalp distance of 4 mm. The coil handle pointed 45° from the midline in the posterior-lateral direction. For T1-T15, a reference point 20 mm from each target along the 45° posterior-lateral direction was defined in MNI space and mapped into subject space with the same transforms as the target. T16 has no MNI coordinate, so the same MNI direction was carried into each scan through that scan’s SynthMorph affine transform, and the reference point was placed 20 mm from the junction along it. The handle direction was the projection of the target-to-reference vector onto the scalp tangent plane.

We simulated a MagStim D70 figure-of-eight coil, using the validated model distributed with SimNIBS [38], at the SimNIBS default rate of change of coil current (dI/dt = 1 A/µs) with default isotropic tissue conductivities [37]. For every participant and target we ran two simulations on the 3T head model: one with the coil placed using the 3T target, and one with the coil placed using the low-field target. This gave 736 simulations in total (23 participants × 16 targets × 2 placements). Simulations used SimNIBS’s OnlineFEM solver, which factorizes the finite-element system once per head model and then solves for many coil positions.

### 2.9 Outcome measures

Targeting error was the Euclidean distance (mm) between each low-field target, in 3T space, and the corresponding 3T target. The region of interest was a 5-mm-radius sphere of gray matter centered on the true target. The true target was the 3T-derived target moved to the centroid of the nearest gray-matter tetrahedron. The outcome was the volume-weighted mean electric-field magnitude |E| over gray-matter tetrahedra whose centroids lay inside this sphere. It was computed for both coil placements, always at the true target. The effect of using the low-field scan was expressed as ΔE = E_LF_ − E_3T_, in V/m and as a percentage of E_3T_. We also recorded the displacement of the coil center on the scalp and the angle between the two handle directions.

### 2.10 Statistical analysis

Targeting errors and electric-field differences were summarized per target and per participant with mean, standard deviation, median and percentiles, separately for the 15 coordinate targets (345 participant–target pairs) and the parcel-junction target (23 pairs). The coordinate targets within a participant share one registration, so participant-level inference for T1–T15 used each participant’s mean across the 15 targets (n = 23); for T16 each participant contributed one value. E_LF_ and E_3T_ were compared with two-sided Wilcoxon signed-rank tests. The T16 error was compared with each participant’s mean error over T1–T15 by a Wilcoxon signed-rank test, and systematic offsets of the low-field junction were tested with one-sample t tests on its x, y and z displacement. Associations between targeting error, coil displacement, handle rotation, parcel overlap and |ΔE| were assessed with Spearman correlations. Analyses used Python (NumPy, SciPy, pandas).

## 3. Results

On a desktop computer without a GPU, SynthSR took under a minute per scan, brain extraction under half a minute, and the affine and deformable registrations a few minutes in total. All steps use freely available software and run without manual input. Parcel-guided targeting is slower: FreeSurfer reconstruction took about 2.7 hours per scan with eight CPU threads, and MSMSulc registration about 30 minutes on a single CPU core.

### 3.1 Registration quality and target locations

All 23 participants were processed and all registrations passed visual and quantitative checks. Brain-mask Dice between the warped MNI template and the subject was 0.980–0.987 for the 3T brains and 0.976–0.985 for the SynthSR brains. After rigid alignment, Dice between the SynthSR and 3T brain masks was 0.962–0.975. All 46 FreeSurfer reconstructions and MSMSulc registrations also completed. In every scan, parcels 46, 9-46d and a9-46v met at a single triple junction. By each participant’s SynthMorph affine transform, the 3T junction (T16) lay on average at MNI (−39, 45, 20), with an SD of 4–5 mm on each axis.

### 3.2 Targeting error

For the coordinate targets (T1–T15), the Euclidean distance between low-field and 3T targets was 2.14 ± 0.95 mm (mean ± SD; median 1.94 mm, IQR 1.40–2.71 mm, 95th percentile 3.93 mm, maximum 5.75 mm; n = 345). Errors exceeded 3 mm in 18.0% of participant–target pairs, 4 mm in 4.9% and 5 mm in 0.3% (one pair).

Error varied more between participants than between targets. Participant means ranged from 1.16 mm (sub-HYPE13) to 4.14 mm (sub-HYPE17). Target means ranged from 1.53 mm (T1) to 2.90 mm (T10) (Table 2). Error increased with the anterior position of the target (Spearman ρ = 0.94 between target mean error and MNI y, p < 0.001) and decreased with its height (ρ = −0.80, p < 0.001). The most superior-posterior targets (T1, T3, T4) had mean errors near 1.5–1.7 mm, and the most anterior targets (T10, T13, T15) had mean errors of 2.6–2.9 mm.

**Table 2.** Targeting error and electric-field change by target (n = 23 participants per target). T1–T15: MNI-coordinate targets; T16: parcel junction. Error: distance between the low-field and 3T targets. E_3T_: mean |E| in the 5-mm gray-matter ROI at the true target with the coil placed from the 3T target (dI/dt = 1 A/µs). ΔE: change in that value when the coil is placed from the low-field target. Coil shift: displacement of the coil center on the scalp.

| Target | Error, mean ± SD (mm) | Error, max (mm) | ΔE, mean ± SD (%) | \|ΔE\|, max (%) | Coil shift, mean (mm) |
|---|---|---|---|---|---|
| T1 | 1.53 ± 0.73 | 3.04 | −0.32 ± 0.47 | 1.26 | 2.06 |
| T2 | 1.75 ± 0.82 | 3.79 | −0.07 ± 0.46 | 0.94 | 2.11 |
| T3 | 1.54 ± 0.67 | 2.85 | −0.20 ± 0.53 | 2.04 | 1.28 |
| T4 | 1.67 ± 0.67 | 3.12 | −0.29 ± 0.60 | 2.00 | 1.69 |
| T5 | 2.42 ± 0.94 | 4.90 | −0.11 ± 0.45 | 1.01 | 2.37 |
| T6 | 1.82 ± 0.79 | 3.59 | −0.45 ± 0.60 | 2.06 | 1.86 |
| T7 | 1.94 ± 0.77 | 4.01 | −0.19 ± 0.68 | 1.58 | 2.02 |
| T8 | 2.36 ± 1.00 | 4.97 | −0.22 ± 0.62 | 1.48 | 2.85 |
| T9 | 1.72 ± 0.62 | 3.28 | 0.18 ± 0.46 | 1.42 | 1.87 |
| T10 | 2.90 ± 1.04 | 5.75 | −0.55 ± 1.25 | 3.77 | 2.31 |
| T11 | 2.55 ± 0.93 | 4.78 | −0.04 ± 0.82 | 2.19 | 2.49 |
| T12 | 2.17 ± 0.85 | 4.57 | 0.30 ± 1.89 | 8.35 | 2.84 |
| T13 | 2.72 ± 0.98 | 4.59 | −0.17 ± 0.70 | 1.56 | 2.75 |
| T14 | 2.42 ± 0.89 | 4.31 | −0.14 ± 0.71 | 1.94 | 2.57 |
| T15 | 2.62 ± 1.00 | 4.66 | −0.19 ± 0.67 | 1.81 | 2.88 |
| T1–T15 | 2.14 ± 0.95 | 5.75 | −0.16 ± 0.82 | 8.35 | 2.26 |
| T16 | 6.05 ± 3.54 | 14.46 | −1.52 ± 2.77 | 9.31 | 5.89 |

**Table 3.**
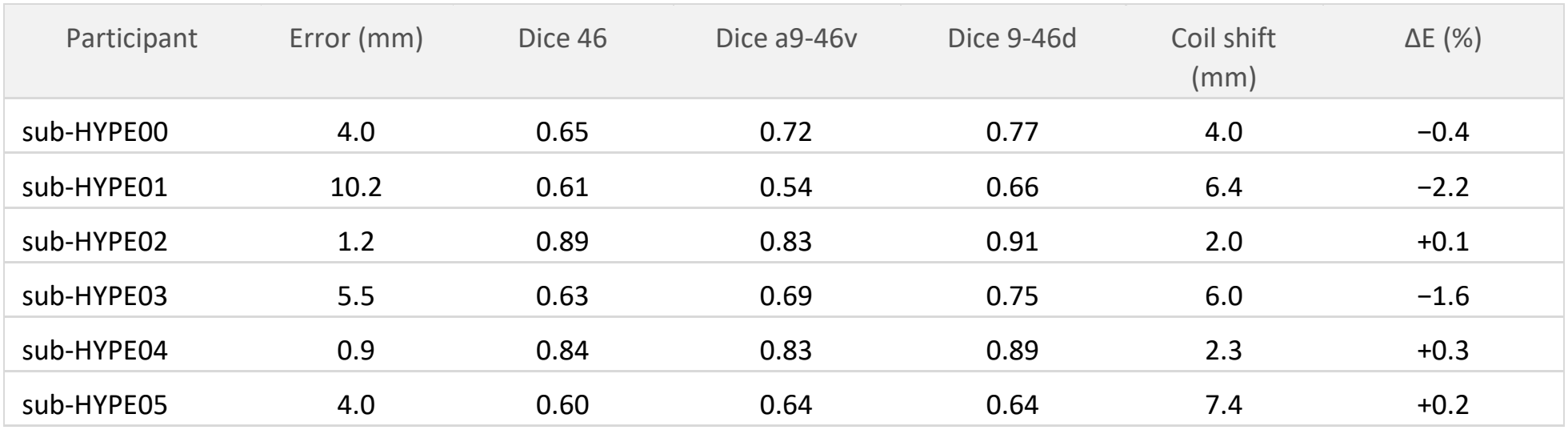
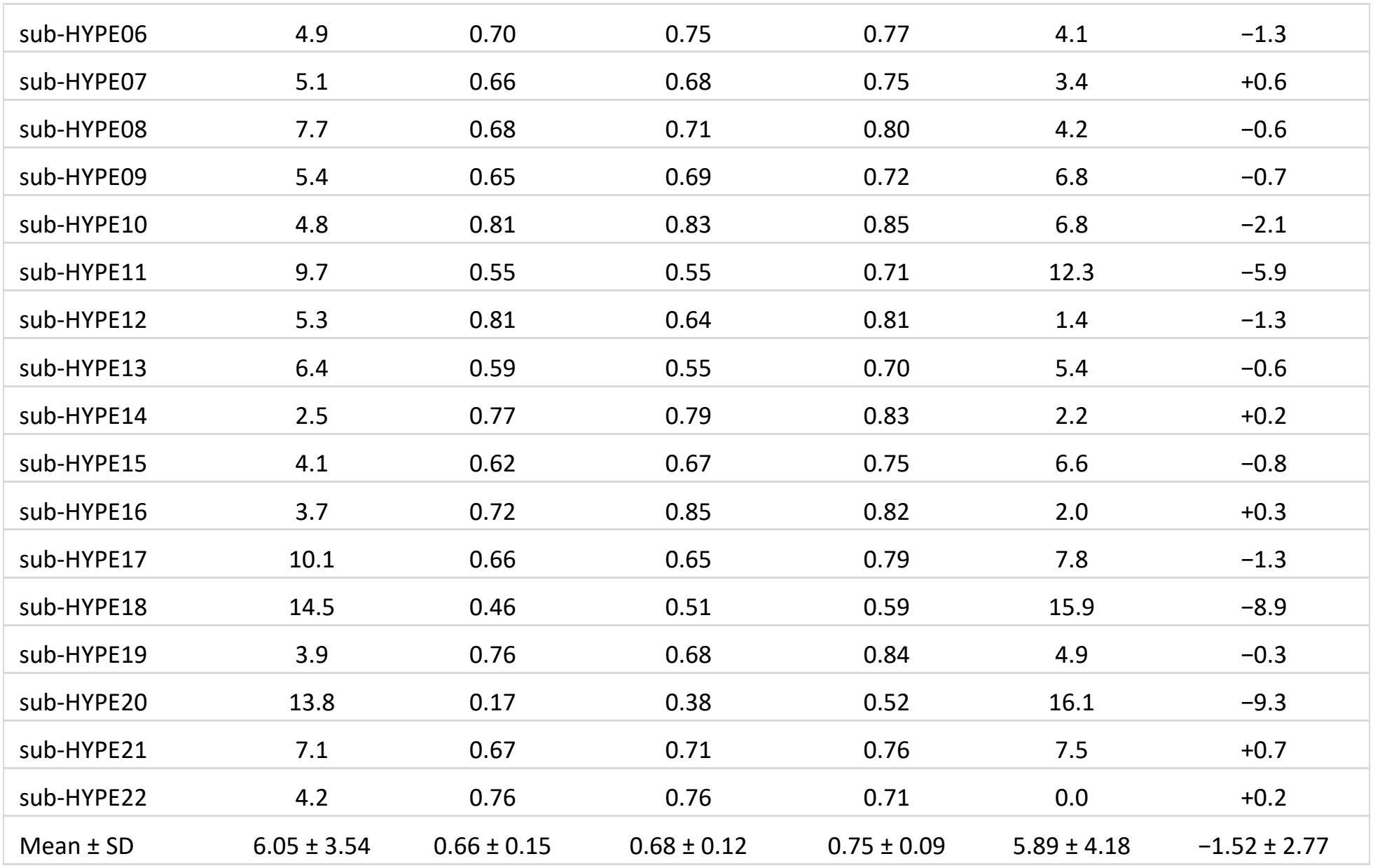
Parcel-junction target (T16) by participant. Error: distance between the low-field and 3T junctions. Dice: overlap of each parcel between the 3T and low-field parcellations. Coil shift: displacement of the coil center on the scalp. E_3T_: mean |E| in the 5-mm gray-matter ROI at the true junction with the coil placed from the 3T junction (dI/dt = 1 A/µs). ΔE: change in that value when the coil is placed from the low-field junction.

| Participant | Error (mm) | Dice 46 | Dice a9-46v | Dice 9-46d | Coil shift (mm) | ΔE (%) |
|---|---|---|---|---|---|---|
| sub-HYPE00 | 4.0 | 0.65 | 0.72 | 0.77 | 4.0 | −0.4 |
| sub-HYPE01 | 10.2 | 0.61 | 0.54 | 0.66 | 6.4 | −2.2 |
| sub-HYPE02 | 1.2 | 0.89 | 0.83 | 0.91 | 2.0 | +0.1 |
| sub-HYPE03 | 5.5 | 0.63 | 0.69 | 0.75 | 6.0 | −1.6 |
| sub-HYPE04 | 0.9 | 0.84 | 0.83 | 0.89 | 2.3 | +0.3 |
| sub-HYPE05 | 4.0 | 0.60 | 0.64 | 0.64 | 7.4 | +0.2 |
| sub-HYPE06 | 4.9 | 0.70 | 0.75 | 0.77 | 4.1 | −1.3 |
| sub-HYPE07 | 5.1 | 0.66 | 0.68 | 0.75 | 3.4 | +0.6 |
| sub-HYPE08 | 7.7 | 0.68 | 0.71 | 0.80 | 4.2 | −0.6 |
| sub-HYPE09 | 5.4 | 0.65 | 0.69 | 0.72 | 6.8 | −0.7 |
| sub-HYPE10 | 4.8 | 0.81 | 0.83 | 0.85 | 6.8 | −2.1 |
| sub-HYPE11 | 9.7 | 0.55 | 0.55 | 0.71 | 12.3 | −5.9 |
| sub-HYPE12 | 5.3 | 0.81 | 0.64 | 0.81 | 1.4 | −1.3 |
| sub-HYPE13 | 6.4 | 0.59 | 0.55 | 0.70 | 5.4 | −0.6 |
| sub-HYPE14 | 2.5 | 0.77 | 0.79 | 0.83 | 2.2 | +0.2 |
| sub-HYPE15 | 4.1 | 0.62 | 0.67 | 0.75 | 6.6 | −0.8 |
| sub-HYPE16 | 3.7 | 0.72 | 0.85 | 0.82 | 2.0 | +0.3 |
| sub-HYPE17 | 10.1 | 0.66 | 0.65 | 0.79 | 7.8 | −1.3 |
| sub-HYPE18 | 14.5 | 0.46 | 0.51 | 0.59 | 15.9 | −8.9 |
| sub-HYPE19 | 3.9 | 0.76 | 0.68 | 0.84 | 4.9 | −0.3 |
| sub-HYPE20 | 13.8 | 0.17 | 0.38 | 0.52 | 16.1 | −9.3 |
| sub-HYPE21 | 7.1 | 0.67 | 0.71 | 0.76 | 7.5 | +0.7 |
| sub-HYPE22 | 4.2 | 0.76 | 0.76 | 0.71 | 0.0 | +0.2 |
| Mean ± SD | 6.05 ± 3.54 | 0.66 ± 0.15 | 0.68 ± 0.12 | 0.75 ± 0.09 | 5.89 ± 4.18 | −1.52 ± 2.77 |

The parcel-junction target (T16) had the largest error of any target: 6.05 ± 3.54 mm (median 5.13 mm, IQR 3.98–7.38 mm, range 0.86–14.46 mm; Table 2). It exceeded 5 mm in 12 of 23 participants and 10 mm in 4 (sub-HYPE01, 17, 18 and 20). The T16 error was about three times each participant’s mean error for T1–T15 (Wilcoxon signed-rank, p < 0.001), and the two were unrelated across participants (ρ = 0.02, p = 0.94). The low-field junction lay posterior to the 3T junction on average (y offset −3.46 ± 4.08 mm, p = 0.001), with no systematic offset in x (−0.18 ± 3.42 mm, p = 0.81) or z (−0.18 ± 3.14 mm, p = 0.78).

For T16, the cortical surfaces from the two scans agreed closely. Within 25 mm of the junction, the median distance between them was 1.02 ± 0.17 mm across participants, and the 95th-percentile distance 2.71 ± 0.87 mm. The parcellations agreed less well: Dice overlap was 0.66 ± 0.15 for parcel 46 (range 0.17–0.89), 0.68 ± 0.12 for a9-46v and 0.75 ± 0.09 for 9-46d. Participants with lower mean Dice had larger targeting errors (ρ = −0.74, p < 0.001), whereas surface distance was unrelated to error (ρ = −0.04, p = 0.84).

### 3.3 Coil placement

For T1–T15, the low-field targets moved the coil center by 2.26 ± 1.57 mm on the scalp (median 2.26 mm, 95th percentile 4.93 mm, maximum 9.42 mm). In 20.9% of pairs the two targets projected to the same scalp node, so the coil did not move. These pairs had smaller targeting errors (mean 1.48 mm, maximum 2.69 mm). The coil handle orientation differed by 2.1 ± 2.0° (95th percentile 5.7°, maximum 15.2°). Coil-center displacement correlated with targeting error (Spearman ρ = 0.51, p < 0.001). For T16, the coil center moved 5.89 ± 4.18 mm (maximum 16.1 mm) and the handle rotated 2.8 ± 2.9° (maximum 10.3°); coil displacement again tracked targeting error (ρ = 0.67, p < 0.001).

### 3.4 Electric field at the true target

For T1–T15, with the coil placed from the 3T target, mean |E| in the gray-matter ROI was 1.34 ± 0.17 V/m at dI/dt = 1 A/µs (participant means 1.09–1.58 V/m). With the coil placed from the low-field target it was 1.33 ± 0.16 V/m. The change in |E| at the true target was −0.16 ± 0.82% (median −0.11%; 5th–95th percentile −1.29% to +0.85%). The absolute change was 0.52 ± 0.66% (median 0.35%, 95th percentile 1.52%). It exceeded 1% in 14.2% of pairs, 2% in 2.3% and 5% in a single pair. Across all pairs the low-field placement delivered between 96.2% and 108.3% of the 3T placement’s field. Per participant, the mean absolute change ranged from 0.24% to 1.20%. At the participant level the low-field placement produced a slightly lower field (median difference −0.001 V/m, mean −0.16%; Wilcoxon signed-rank, p = 0.033). The absolute field change correlated with targeting error (ρ = 0.32, p < 0.001). It correlated more strongly with coil-center displacement (ρ = 0.42, p < 0.001) and about as strongly with the change in handle orientation (ρ = 0.30, p < 0.001). Across participants, mean targeting error and mean absolute field change were correlated (ρ = 0.61, p = 0.002).

For T16, mean |E| was 1.10 ± 0.23 V/m with the coil placed from the 3T junction (participant range 0.59– 1.51 V/m) and 1.08 ± 0.23 V/m with the coil placed from the low-field junction (Wilcoxon signed-rank, p = 0.003; lower in 15 of 23 participants). The change was −1.52 ± 2.77% (median −0.61%), and the absolute change had a median of 0.67% (IQR 0.31–1.46%). It exceeded 2% in 5 of 23 participants and 5% in 3: sub-HYPE20 (−9.3%), sub-HYPE18 (−8.9%) and sub-HYPE11 (−5.9%). These three had targeting errors of 9.7– 14.5 mm and the three largest coil shifts (12.3–16.1 mm). Low-field placement delivered 90.7–100.7% of the 3T field. The absolute field change correlated strongly with targeting error (ρ = 0.83, p < 0.001) and coil shift (ρ = 0.68, p < 0.001).

## 4. Discussion

SynthSR-enhanced 64 mT MRI located MNI-defined DLPFC targets within about 2 mm of the targets defined on 3T MRI, and the resulting coil placements changed the electric field at the true target by less than 1% on average. For MNI-based personalized targeting, a portable ultra-low-field scan was therefore a close substitute for a conventional 3T scan in this cohort. However, for parcel-guided targeting the low-field junction lay about 6 mm from the 3T junction and in three participants the coil moved far enough to lose 6–9% of the field.

The mean error of 2.1 mm for the coordinate targets is small compared with the errors that personalized targeting is meant to remove. Scalp heuristics miss the DLPFC in more than a third of patients [2]. Cap-based F3 placement deviates from its intended site by about 10.7 mm on average [4]. The 95th-percentile error here (3.9 mm) was less than half that average. It was also small relative to the differences between candidate targets: the 15 coordinates in Table 1 are a median of 19.8 mm apart, and 96% of pairs are more than 3.9 mm apart.

Error grew steadily toward the front of the head. The posterior-superior targets (T1, T3, T4) had mean errors near 1.5 mm, and the most anterior targets (T10, T13, T15) near 2.6–2.9 mm. Anterior frontal regions may be less well resolved at 64 mT or reconstructed less faithfully by SynthSR. Error varied more between participants (1.2–4.1 mm) than between targets, which suggests that scan quality in an individual matters more than target location.

### 4.1 Effect on the delivered electric field

Targeting errors of about 2 mm had almost no effect on the field at the true target. The mean absolute change was 0.52%, and 98% of pairs changed by less than 2%. By contrast, cap-based placement in one study gave some individuals less than half of the intended on-target field [4]. The field change depended more on how the coil moved than on the target error itself. Projection to the nearest scalp node can move the coil further than the target moves. On a curved scalp, a sideways target shift at depth d below scalp with local radius of curvature ρ moves the coil center, 4 mm above the scalp, by a factor of about (ρ + 4)/(ρ − d), and snapping to mesh nodes adds small jumps.

### 4.2 Parcel-guided targeting

The larger parcel-guided error did not come from the cortical surfaces. Within 25 mm of the junction, the low-field and 3T surfaces lay about 1 mm apart, and surface distance did not predict error. The error came from where the atlas landed on those surfaces. Parcel overlap between scans was moderate (mean Dice 0.66–0.75), and participants with the poorest overlap had the largest errors. MSMSulc aligns each sphere to the template by sulcal depth alone [33,34], so small differences in reconstructed folding shift parcel boundaries. A triple junction is especially sensitive, because it sits where three such boundaries meet.

Two further observations fit this account. Errors for the two approaches were unrelated across participants, so the parcel-guided error does not simply reflect poor scans in some individuals. The low-field junction was also displaced posteriorly by about 3.5 mm on average, which suggests a systematic difference in how SynthSR-derived folding registers to the template. The MNI-coordinate pipeline, by contrast, used a volumetric warp estimated from the whole brain image, which averages over many folds. Parcel-guided targeting from low-field scans might be improved by using both T1- and T2-weighted SynthSR outputs for surface reconstruction, by registering with features beyond sulcal depth, or by targeting the center of parcel 46 [16], which may be more stable than a junction of three parcels.

### 4.3 Limitations

This study has the following limitations: 1) All participants were healthy adults. Patients with depression may move more during scanning, and older patients may have atrophy that challenges both SynthSR and registration. 2) The 3T-derived targets were taken as ground truth, but they are themselves estimates from registration. Our error measures agreement between scanners, not absolute anatomical accuracy, and we did not assess the test-retest reliability of either target at 3T. 3) The same registration tools were used for both scans. Other registration methods could give different agreement. 4) We used one low-field acquisition, the isotropic T1w scan from a single site and session. Other low-field sequences, such as the anisotropic axial, coronal and sagittal scans or the T2w scans, were not tested. 5) We tested MNI-coordinate targets and one parcel-guided target. Connectivity-guided targets require functional MRI, which is not available on current portable scanners. 6) The parcel junction was found with folding-based registration (MSMSulc) only, from T1-weighted reconstructions without manual editing, and was defined as the meeting point of three parcels. Multimodal registration, T2-weighted inputs, edited surfaces or a parcel-center target could give different agreement. 7) Coil centers were snapped to scalp mesh nodes, which quantized small target shifts. Fields were computed only on the 3T head model and summarized as the mean |E| in a 5-mm sphere. We did not model head models built from the low-field scan, neuronavigation registration error, or coil-tracking error.

### 4.4 Conclusion

In 23 healthy adults, portable 64 mT MRI enhanced with SynthSR located MNI-based DLPFC targets within about 2 mm of 3T-derived targets, and the resulting coil placements delivered nearly the same electric field to the true target. A parcel-guided target located on the cortical surface was less reliable, with a mean error of 6 mm and a maximum of 14.5 mm, because the surface-based atlas registration was sensitive to small differences in reconstructed folding.

These results support pairing van-based TMS with portable MRI. A mobile clinic equipped with both could scan a patient at the first visit and define a personalized target within a few minutes and without a referral to a hospital MRI service. On present evidence this applies to coordinate-based targets; parcel-guided targets from low-field scans would need confirmation on a conventional scan and longer computational time. Prospective studies in patients should now test these workflows with neuronavigation.

## Data Availability

This study used only openly available data from OpenNeuro dataset ds006557 (https://openneuro.org/datasets/ds006557). All code used for processing, targeting, electric-field simulation and statistical analysis, together with the derived results, is available at https://github.com/yvalter/ulf-mri-dlpfc-targeting.

https://openneuro.org/datasets/ds006557/versions/1.0.2

https://github.com/yvalter/ulf-mri-dlpfc-targeting

## Code availability

All code used in this study is available at **https://github.com/yvalter/ulf-mri-dlpfc-targeting**. This includes the scripts for SynthSR processing, registration and target mapping, cortical surface registration and junction detection, electric-field simulation, and statistical analysis. The MRI data are openly available on OpenNeuro (ds006557).

## Notes

### Competing Interest Statement

YV, NK and AD are employees of Soterix Medical, Inc., which develops brain-stimulation and neuronavigation technology. YV is the inventor on a pending U.S. provisional patent application (No. 64/228,235) covering the low-field MRI-guided TMS targeting method described in this manuscript.

### Author Declarations

The study used ONLY openly available human data that were originally located at OpenNeuro, dataset ds006557 (version 1.0.2): https://openneuro.org/datasets/ds006557/versions/1.0.2

